# Lower-Limb Electromyography as a Robust Hands-Free Wheelchair Interface Across Indoor and Outdoor Environments

**DOI:** 10.64898/2026.12.02.26369066

**Authors:** Amin Olamazadeh, Dominik I. Braun, Matthias Kalenberg, Annika Ritter, Jonas Walter, Jens Fürst, Matthias Ponfick, Alessandro Del Vecchio

## Abstract

Powered wheelchairs provide mobility for individuals with motor impairments. However, conventional hand-operated joysticks require sufficient upper-limb function and limit hand availability for interaction with the environment. We developed a hands-free powered wheelchair interface using a 32-channel surface electromyography (EMG) bracelet positioned around the lower leg. The interface combined multinomial logistic regression for ankle movement decoding with a prediction-buffered cruise-control strategy, enabling users to maintain motion without sustained muscle activation. The system was evaluated with 14 healthy participants across cursor control, virtual driving, and indoor and outdoor wheelchair navigation, and with one participant with neurologically complete spinal cord injury (SCI) during cursor control and outdoor wheelchair navigation. In healthy participants, mean effective control accuracy during cursor-control validation was 90.9 ± 6.0%, 95.3 ± 2.9%, and 91.4 ± 4.8% in the virtual, indoor, and outdoor experimental phases, respectively. Indoor route adherence exceeded 97%. Under identical wheelchair speed limits, outdoor route completion times were 9.66 ± 0.69 min with EMG and 8.11 ± 0.14 min with joystick control, corresponding to 84% of joystick-controlled traversal speed. Amplitude-based EMG activation was detected during 35.5 ± 15.6% of outdoor driving time. The participant with SCI achieved 87.0% effective control accuracy and completed the outdoor route at 79% of joystick-controlled traversal speed. No collisions occurred during supervised wheelchair trials. This study presents one of the first demonstrations of powered wheelchair navigation in real-world outdoor environments using lower-limb EMG. These findings support the feasibility of lower-limb EMG as a complementary access pathway for hands-free powered mobility.

## I. Introduction

**L**OSS of mobility is a common consequence of neurological conditions and traumatic injury, including stroke, spinal cord injury (SCI), and other neural lesions [1]. Wheelchairs are among the most widely used assistive devices for restoring independence, with an estimated 80 million people worldwide requiring one [2]. Powered mobility becomes increasingly necessary as motor impairment grows more severe, and for many users it is essential for daily activities and social participation [3]–[5]. Among these conditions, SCI is an important cause of long-term reliance on powered mobility and often leaves only limited residual motor function for device control [6], [7].

Powered wheelchairs are commonly operated using a hand-controlled joystick, which provides proportional control of movement direction and speed but requires sufficient upper-limb motor function, proprioception, and coordination [8]– [11]. Joystick operation also limits hand availability for interaction with the environment, even in users with intact upper-limb function. For users who cannot reliably operate a joystick, alternative control approaches, including mouth- or tongue-based interfaces, eye tracking, and EEG-based brain–computer interfaces, have been investigated [12]–[14]. Reliable wheelchair control requires limiting user burden while maintaining safety. Collaborative-control strategies can support navigation with intermittent user inputs [15].

Surface electromyography (EMG) is widely used to detect muscle activity for human–machine interaction [16]. Although EMG can detect brief muscle activations, control strategies in which continuous motion depends on ongoing activation may increase fatigue and reduce long-term usability [17]. Importantly, residual voluntary motor commands can generate detectable EMG activity below the neurological level of injury, even after motor-complete SCI and in the absence of clinically visible movement [18]–[22]. Heald et al. reported significant below-injury EMG activity in 16 of 24 individuals with motor-complete cervical SCI, suggesting that lower-limb muscles may provide a viable command source for assistive technologies [19].

Recent high-density EMG studies further showed that motor neurons innervating functionally paralyzed muscles can still be voluntarily modulated and organized into task-related motor-unit activity, supporting the presence of preserved neural drive after SCI [22], [23]. Beyond their use as a control signal, repeated attempts to recruit such residual activity may also help engage spared neuromuscular pathways and improve signal modulation over time [24]–[26].

Despite this potential, lower-limb EMG remains underexplored for powered-wheelchair control, particularly in studies that move beyond laboratory decoding to functional wheelchair navigation. Most existing EMG-based wheelchair systems rely on upper-limb signals, hand gestures, or control schemes that depend on sustained activation [27]–[29]. This leaves two key challenges insufficiently addressed: first, whether lower-limb EMG can provide a reliable hands-free command source for real-time wheelchair navigation; and second, how such a system can be designed to minimize the need for continuous muscle activation during driving.

Lower-limb EMG may offer an alternative control source for individuals with impaired upper-limb function while enabling hands-free mobility for users who can operate conventional joysticks. To address these challenges, we developed a lower-limb EMG-based neural interface for hands-free powered-wheelchair control that combines discrete intention decoding with a prediction-buffered cruise-control strategy. Cruise control was motivated by functional wheelchair mobility, and particularly by outdoor navigation, where long periods of maintained forward motion are required.

We evaluated this framework progressively (Fig. 1), from cursor control and virtual driving (Fig. 2) to structured indoor and outdoor wheelchair navigation, including a feasibility demonstration in an individual with SCI.

**Fig. 1.**
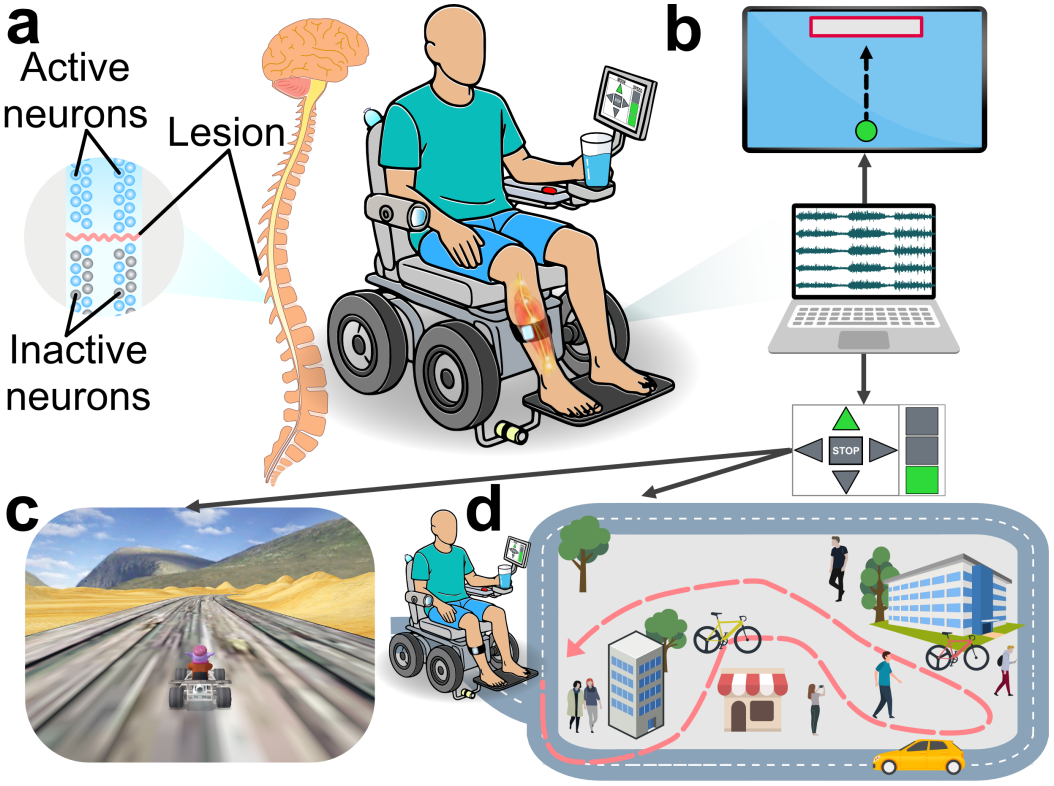
Overview of the surface electromyography (EMG)-based neural interface of the lower-limb and validation pipeline. (a) Conceptual illustration of spinal cord injury and residual muscle activity below the lesion, recorded from the calf using high-density surface EMG. (b) Real-time decoding pipeline in which EMG signals are processed to classify ankle movement intentions. Decoded predictions were first used for cursor control. (c) Virtual validation environment used for safe closed-loop driving task. (d) Real-world powered-wheelchair operation during indoor and outdoor navigation.

**Fig. 2.**
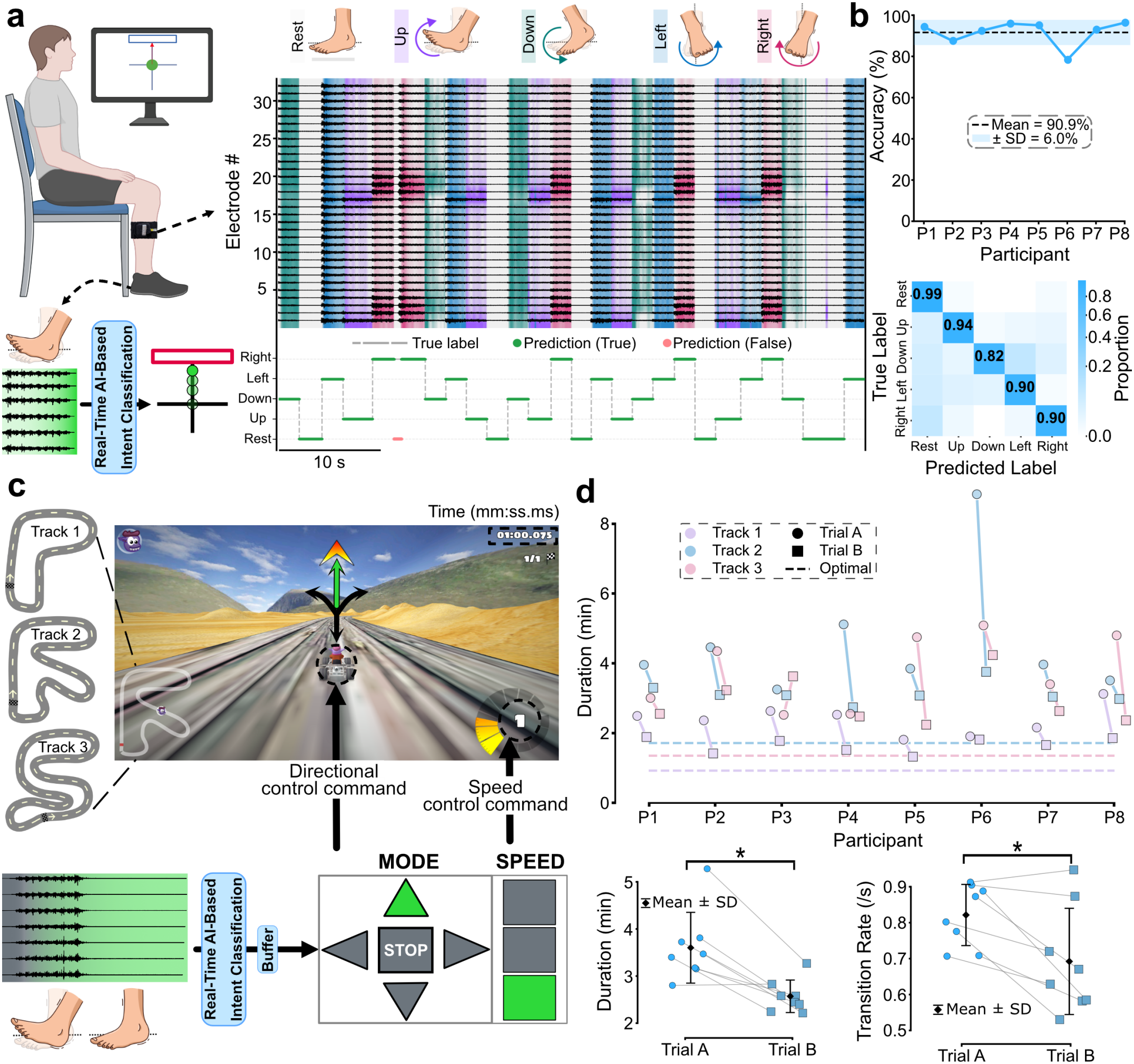
Virtual neural interface evaluation. (a) Representative cursor-control recording from Participant 2. Top: multi-channel EMG, with the background shaded by the raw decoded command and intensity proportional to normalized RMS amplitude. Bottom: the corresponding confirmed control state, showing the requested class (dashed), correctly decoded frames (green), and sustained errors that changed the confirmed state (red). Brief misclassifications in the raw command do not reach the confirmed control state. (b) Cursor-control performance. Top: participant-level effective control accuracy. Bottom: pooled row-normalized confusion matrix (per-class recall; nonlinear color scale). (c) Closed-loop virtual driving in SuperTuxKart [33], where decoded movement classes controlled steering and cruise-speed levels. (d) Driving performance. Top: completion time per participant and track for two trials with AI reference times. Bottom: group comparison of completion time and transition rate. Asterisks indicate statistical significance.

## II. Materials and Methods

### A. Study design and participants

We included 15 participants: 14 healthy adults (6 females, 8 males; aged 20–29 years, mean age = 27.1 years) and one participant with SCI. Participants took part in up to three experimental phases (Virtual, Indoor, Outdoor; Supplementary Table 1). Healthy participants reported no neurological, neuromuscular, or movement-related disorders. The SCI participant was a male wheelchair user aged 40–44 years with neurologically complete SCI (ASIA Impairment Scale, AIS A), a sensory level of T12, and a motor zone of partial preservation (ZPP) extending to S1 (Supplementary Table 2). The more functionally impaired left leg was selected for EMG acquisition and control. Within the ZPP, clinical assessment indicated largely preserved ankle muscle strength (Medical Research Council grades of 5 for dorsiflexion and 5− for plantarflexion), with impaired voluntary motor control, reduced sensation, pain during strong activation, and spastic muscle activity.

Among the healthy participants, the same eight completed both the Virtual and Indoor phases, nine completed the Outdoor phase, and three of these participated in all three phases. The participant with SCI completed cursor-control validation followed by the Outdoor wheelchair-navigation task, but did not complete the virtual-driving or Indoor wheelchair-navigation tasks. All participants provided written informed consent in accordance with the Declaration of Helsinki. The study was approved by the Ethics Committee of Friedrich-Alexander-Universität Erlangen–Nürnberg (approval number 25-434-Sm).

### B. Hardware

1. *EMG Acquisition System:* EMG was recorded using a circumferential bracelet (HD20MM1602B) with two rows of 16 dry electrodes (20 mm inter-row spacing) connected to a Muovi wireless probe (both OT Bioelettronica, Turin, Italy). Placement was guided by palpation of the tibialis anterior (TA), with the array positioned to approximately span the medial and lateral gastrocnemius regions around the same transverse level (Fig. 3(a)). This circumferential placement covered the tibialis anterior region, the lateral lower-leg compartment, and the medial and lateral gastrocnemius regions. The classifier operated on the resulting spatial EMG patterns rather than signals from isolated muscles. We placed the reference electrode at the ankle. Signals were sampled at 2,000 Hz and streamed wirelessly in 18-sample frames, corresponding to 9 ms of acquired EMG data per frame.
2. *Wheelchair Platform:* A commercial powered wheelchair (TDX SP2, Invacare, Isny, Germany) was used for indoor and outdoor navigation experiments. An onboard computer mounted on the rear of the wheelchair executed the real-time EMG processing pipeline and communicated with the wheelchair controller via the Robot Operating System 2 (ROS 2), enabling external velocity commands to be transmitted directly to the drive system.

**Fig. 3.**
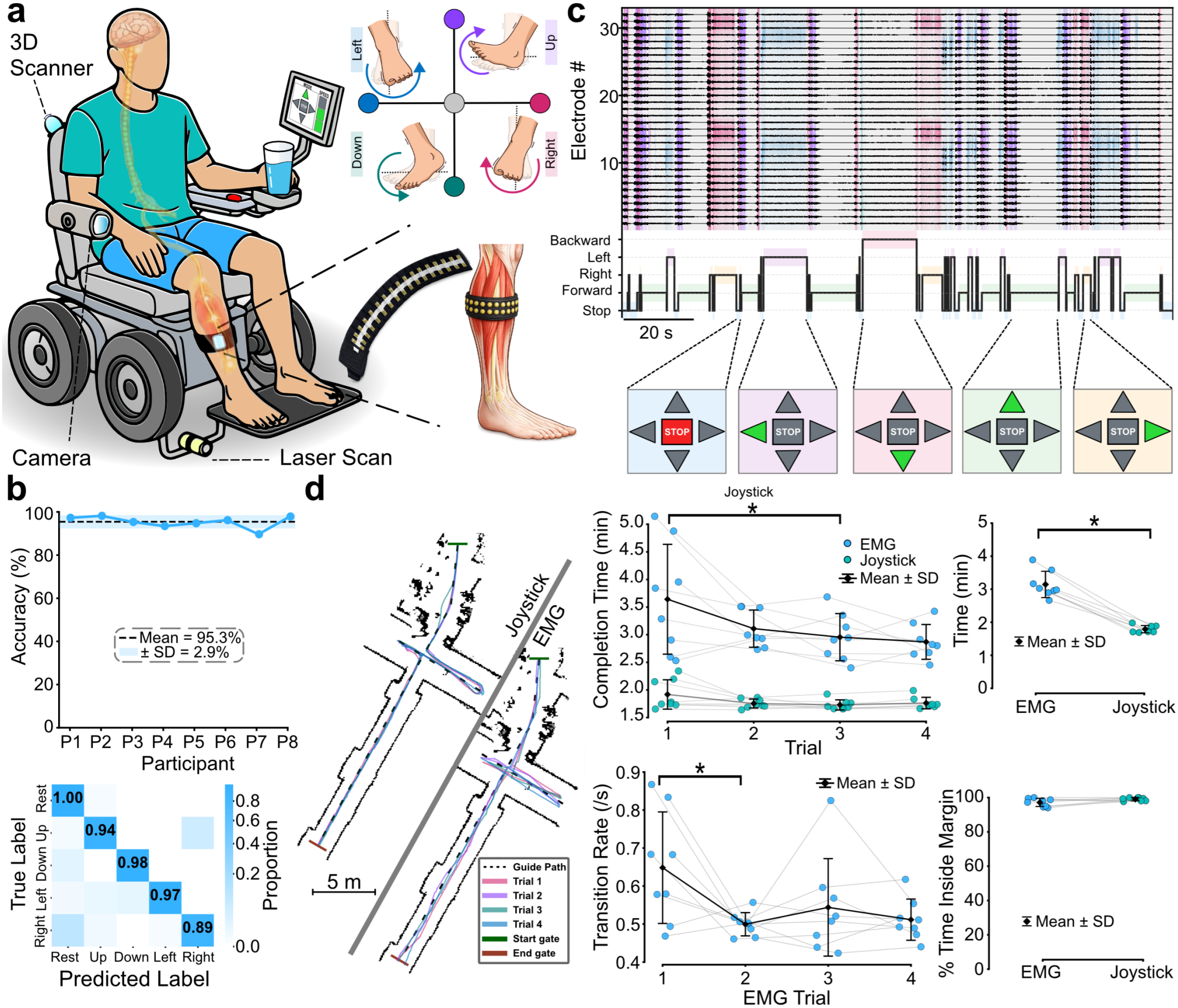
Indoor wheelchair navigation. (a) Participants controlled a powered wheelchair using ankle-movement commands decoded from lower-limb EMG. Wheelchair trajectories were recorded using onboard sensors. (b) Cursor-control performance. Top: participant-level effective control accuracy. Bottom: pooled row-normalized confusion matrix (per-class recall; nonlinear color scale). (c) Representative real-time decoding during wheelchair operation (Participant 3, Trial 3). Black traces show filtered multi-channel EMG signals (vertically offset). Colored segments indicate predicted classes with intensity proportional to normalized RMS amplitude; the lower panel shows the corresponding cruise-control modes. (d) Indoor navigation along the structured 42 m route. Left: reconstructed wheelchair-center trajectories of Participant 3 under EMG and joystick control relative to the guide path and predefined permitted tolerance band. Middle: completion time and transition rate across trials. Right: participant-level comparison of control modalities for completion time and percentage of time for which the wheelchair-center trajectory remained within **±**0.5 m of the guide path. Each point represents one participant averaged across the four formal trials per modality, and lines connect paired EMG and joystick values from the same participant. Summary markers indicate mean **±** SD. Asterisks indicate significant paired comparisons (***p <* 0.05**).

For safety during experimental testing, maximum velocities were limited at the wheelchair level to 2.6 km/h for forward motion and 0.5 km/h for backward and turning movements in both the EMG and joystick conditions. Under joystick control, velocity remained proportional within these limits, allowing both in-place rotation and turning during forward motion. For EMG control, decoded movement intentions were mapped to discrete cruise-control states (Forward, Backward, Left, Right, Stop), with three forward speed levels (1.0, 1.8, and 2.6 km/h) and backward motion limited to 0.5 km/h. Therefore, the joystick condition served as a reference benchmark under matched wheelchair velocity limits, rather than as a control condition with identical control richness. All wheelchair trials were supervised, with a hardware emergency stop available.

### C. Software architecture

A custom framework implemented in Python 3.10 handled real-time EMG acquisition, processing, visualization, and control (Supplementary Note 1). Decoded control states were converted into velocity commands and transmitted to the wheelchair controller via ROS 2. The EMG decoding pipeline required no GPU acceleration and also operated in real time on a Raspberry Pi 5.

### D. Experimental Overview

Participants completed up to three experimental sessions: virtual driving, indoor wheelchair navigation, and outdoor wheelchair navigation. Each session included participant-specific calibration, model training, and online cursor-control validation.

### E. EMG Data Acquisition Protocol

Before data collection, we excluded channels showing excessive noise, unstable baseline, or signal saturation based on visual inspection in the graphical user interface. Noisy-channel exclusion was performed before model training and online testing and was kept fixed within each experimental session. Across the 25 healthy sessions, 3.2 ± 2.4 of 32 channels were excluded. No channels were excluded for the SCI participant. Directional ankle movements were cued using a graphical interface with a pointer indicating the target direction. Five classes were defined: rest, dorsiflexion (Up), plantarflexion (Down), and inversion and eversion mapped to leftward and rightward cursor movements according to the anatomical movement direction of the foot. For the SCI participant, the movement-to-command mapping was individually adapted, with dorsiflexion, plantarflexion, and inversion corresponding to Left, Up, and Right, respectively. Because the movement attempt that would have been assigned to the *Down* command caused pain during activation, this command was excluded from the SCI protocol. The SCI participant was therefore trained and evaluated using Rest and three active movement classes: *Up, Left*, and *Right*.

To collect the training dataset, participants performed a visually cued task in which the pointer moved from the origin to the target, remained there for 5 s, and returned to the origin (Supplementary Note 2). Recorded samples were time-aligned with the visual cues, and total training data acquisition lasted approximately 104 s for healthy participants and 84 s for the SCI participant due to the exclusion of one movement class. The short training duration was chosen to approximate a practical calibration procedure for real-world assistive device use.

### F. Signal Processing and Classification

Signal preprocessing and feature extraction followed the approach described in [21]. Each channel was band-pass filtered (20–500 Hz) and notch filtered at 50 Hz and its harmonics using second-order Butterworth filters with preserved states across frames. Channel-wise root mean square (RMS) features were computed using a 360-sample (180 ms) sliding window and smoothed using a second-order low-pass Butterworth filter at 35 Hz. Movement labels were derived from cursor trajectories, assigning the outer thirds of each transition to Rest and the movement class, respectively, while excluding the middle third. Frame labels were assigned by majority voting across samples. Features were z-score normalized using channel-specific means and standard deviations computed across all retained training frames.

Classification was performed using L2-regularized multinomial logistic regression implemented in scikit-learn [30], with a fixed inverse regularization strength of *C* = 1.0 and the LBFGS solver (maximum 1000 iterations). Logistic regression was selected for its reliable performance in EMG pattern recognition, low computational complexity, and efficient training [31], [32]. Participant- and session-specific models were trained without hyperparameter tuning or cross-validation and evaluated independently during the subsequent online cursor-control task. During online decoding, the same preprocessing, feature extraction, and normalization procedures were applied using the training statistics. Data were processed in 18-sample frames at 2,000 Hz, yielding classifier updates at approximately 111 Hz. To improve robustness, classifier outputs were smoothed using a rolling majority vote over 15 consecutive predictions (∼135 ms).

### G. Control Interface

1. *Cursor control:* A cursor-control task was used to evaluate real-time decoding performance. Online classifier outputs (∼111 Hz) controlled a two-dimensional cursor in a normalized workspace (−1 to +1), with directional predictions producing incremental movement and rest producing no movement. Cursor velocity was 0.30 workspace units/s (∼2.3 s from center to target boundary). After a brief familiarization period (∼1 min), participants completed directional and Rest trials in pseudo-randomized order. Directional targets required a 0.5 s hold, whereas Rest trials lasted 2.0 s, during which participants were instructed to maintain the cursor at the center. Target direction served as the ground truth. To quantify stable online decoding of the requested control state rather than movement-onset responsiveness, scoring on each directional trial began only once the cursor first left a small radius around the workspace center (0.10 normalized units, ∼14% of the center-to-target distance), marking cursor movement onset and adapting the excluded interval to each participant’s response latency. Recentering and directional target dwell periods were also excluded. Rest trials were scored in full from trial onset. We report two metrics. Frame-wise accuracy is the per-frame agreement between the decoded and requested command. Effective control accuracy scores decoding at the level of confirmed control states, since the wheelchair acts on confirmed commands rather than on individual frames. A misclassification counts as an error only if it persists long enough to change the confirmed state, using the same 30-update confirmation buffer of ∼270 ms implemented in the wheelchair controller.
2. *Cruise Control:* To avoid requiring sustained muscle activation during wheelchair navigation, we converted decoded EMG predictions into persistent cruise-control states that maintained motion between muscle commands (Fig. 3(c)). For healthy participants, decoded *Up, Down, Left*, and *Right* classes were mapped to *Forward, Backward, Left*, and *Right* control states, respectively. Commands were confirmed using consecutive predictions before state transitions, with confirmation durations selected empirically during system development and fixed across participants and experimental conditions. Before a change in control direction was accepted, the majority-vote output was required to remain stable for 30 consecutive updates (∼270 ms). Following direction confirmation, a 20-update buffer (∼180 ms) preceded the initiation of Forward or Backward cruise from a stationary state, resulting in a nominal controller delay of approximately 450 ms after a stable change in the majority-vote output. Forward cruise was initiated at speed level 1. Once engaged, the Forward cruise mode and selected speed persisted even when the decoded command returned to Rest. Sustained Forward commands increased speed stepwise. A 1.3-s cooldown between successive speed increases prevented rapid progression through the cruise-speed levels. Sustained Backward output reduced the forward cruise-speed level and, when continued at the lowest level, initiated backward motion.

*Left* and *Right* commands were handled separately. When a lateral direction was confirmed, the controller first interrupted any active cruise by issuing a *Stop* command after 15 updates (∼135 ms), cancelling forward or backward motion. After 25 updates (∼225 ms) from the same confirmation event, an in-place turning command was initiated. Sustained *Left* or *Right* input maintained turning until the return to *Rest* was confirmed, after which the controller remained in *Stop*. The nominal controller delay for turning was approximately 495 ms after a stable change in the majority-vote output. Visual feedback displayed the active control state and cruise-speed level in real time. Both virtual and real wheelchair experiments used the same high-level command structure. During real wheelchair operation, *Forward* and *Backward* produced linear motion, *Left* and *Right* produced in-place rotation, and *Stop* halted all motion. Transition rate was defined as the number of changes between control states (*Forward, Backward, Left, Right, Stop*) per second.

### H. Experimental Protocol

1. *Virtual Neural Interface Evaluation:* After participant-specific calibration and model training, participants completed 4 min of cursor-control validation followed by a closed-loop virtual driving task in SuperTuxKart [33] (Fig. 2). Decoded movement classes were mapped to high-level control commands (*Forward, Backward, Left, Right, Stop*). Forward motion used three cruise-control levels corresponding to 50%, 75%, and 100% of maximum *Forward* speed. Turning combined steering with moderate forward motion, backward motion was triggered by *Down* predictions, and *Stop* reset throttle and steering. Participants then completed three custom tracks created with the SuperTuxKart track editor [34], with increasing geometric complexity, each performed twice in fixed order (six trials total), with a standardized 2-min rest period between trials. For reference, each track was also completed by the built-in AI driver under identical conditions to estimate an optimal completion time. Because the purpose of the repeated virtual-driving evaluation was to assess overall short-term adaptation to the control interface rather than differences between individual track geometries, completion time and transition rate were averaged across the three tracks within each repetition before comparing Trial A and Trial B.
2. *Indoor Wheelchair Navigation:* The indoor evaluation compared EMG and joystick control under the same experimental conditions. After subject-specific calibration, decoding performance was briefly validated using the cursor-control task (2 min). Participants then navigated a predefined 42 m route marked with dashed adhesive tape, including straight segments, multiple turns, and Backward sections. The marked line served as a visual guide rather than a path that participants were required to follow precisely. Before testing, participants were instructed that the center of the wheelchair could deviate by up to ±0.5 m from the guide path. Route adherence was subsequently quantified as the percentage of time for which the reconstructed wheelchair-center trajectory remained within this predefined tolerance band. Before testing, participants completed a 5-min joystick warm-up followed by a 5-min practice with the EMG cruise-control interface. Each participant completed eight formal trials, four with EMG and four with joystick control, with randomized order such that no modality occurred more than twice consecutively. Wheelchair motion was recorded using onboard laser scanners, cameras, and 3D LiDAR for post hoc trajectory reconstruction and comparison between control modes.
3. *Outdoor Wheelchair Navigation:* At the start of the session, participants performed a brief dorsiflexion maximum voluntary contraction (MVC) (∼3 s) guided by a graphical cue to obtain a direction-specific amplitude reference. Dorsiflexion was selected because it could be performed stably within the wheelchair footplate configuration and, in healthy participants, corresponded to the forward command used predominantly during navigation. This dorsiflexion MVC reference was reported descriptively and was not used to normalize navigation amplitudes or identify periods of EMG activation. We then validated decoding performance using the cursor-control task (2 min). Participants subsequently navigated a predefined outdoor loop of approximately 320 m, including straight segments, wide turns, and a turnaround section, in a natural environment with uneven surfaces, pedestrians, bicycles, and vehicles. Participants were instructed about the route before the trial. Each participant completed the loop once with EMG control and once with joystick control, with order counterbalanced across participants. Speed limits matched those used in the indoor experiments, and completion time was defined as the duration from movement onset to return to the starting location.

### I. Subjective Evaluation

After indoor wheelchair navigation, participants completed the System Usability Scale (SUS) [35] and NASA Task Load Index (NASA-TLX) [36] to assess usability and perceived workload. The same questionnaires were administered to the SCI participant after the outdoor session.

### J. EMG Amplitude Analysis

EMG amplitude was quantified offline using channel-wise RMS values computed from filtered signals with a 512-sample window and 480-sample overlap, expressed in mV. After exclusion of noisy channels, RMS amplitudes were averaged across retained channels to obtain summary measures for visualization and analysis. For the dorsiflexion MVC reference recording, the maximum RMS value in each channel was identified and averaged across channels to obtain a participant-level dorsiflexion reference amplitude. During outdoor navigation, periods of EMG activation were detected from the channel-averaged RMS signal using a participant-specific baseline defined as the 30th percentile of the outdoor recording. A hysteresis detector was applied with an activation-onset threshold of baseline + 0.01 mV and an activation-offset threshold of baseline + 0.005 mV. These parameters were selected empirically to identify activation bursts above baseline fluctuations (Supplementary Note 3). Mean RMS amplitude during outdoor navigation and direction-specific RMS amplitudes were calculated within the detected activation periods, with directional frames assigned according to the decoded *Up, Down, Left, and Right* classes.

### K. Statistical Analysis

For participant-level paired comparisons, paired differences were inspected visually and assessed using the Shapiro–Wilk test. Because of the small sample sizes, the Shapiro–Wilk test was used only to identify clear departures from normality rather than to confirm normality. No clear departures from normality were observed for the paired differences in any of the reported participant-level comparisons (all *p >* 0.20). Paired outcomes were summarized as mean ± standard deviation (SD) and compared using two-tailed paired *t*-tests. Effect sizes were reported as absolute Cohen’s *d*_*z*_ values, with the direction of effects described in the text. Statistical significance was defined as *α* = 0.05. Given the small sample sizes and staged feasibility design, inferential tests were interpreted as exploratory, and trial-to-trial comparisons were not corrected for multiple comparisons. Decoding performance was summarized descriptively using accuracy, macro-averaged F1-score, and row-normalized confusion matrices. Unless otherwise noted, reported accuracy, F1-score, and confusion matrices refer to the effective (buffer-confirmed) metric, with frame-wise accuracy additionally reported for reference. No inferential tests were performed on individual frames because consecutive frames were temporally correlated.

For the primary indoor EMG–joystick modality comparison, completion time and route-adherence values were first averaged across the four formal trials within each participant and control modality. Individual trial values were additionally used to examine performance changes across repetitions, assess within-participant variability, and perform exploratory trial-to-trial comparisons.

## III. Results

### A. Virtual Neural Interface Performance

Online decoding was validated using the cursor-control task (Fig. 2(b)). Across participants (*n* = 8), the mean participant-level effective control accuracy reached 90.9 ± 6.0% (frame-wise: 87.3 ± 7.6%). The pooled macro-averaged F1-score was 0.91, with class-wise performance shown in the row-normalized confusion matrix (Fig. 2(b), bottom).

Individual completion times for each track and repetition are shown in Fig. 2(d). Completion time decreased significantly from Trial A (3.60 ± 0.75 min) to Trial B (2.57 ± 0.35 min) (paired *t*-test: *t*(7) = −4.78, *p* = 0.002, *d*_*z*_ = 1.69), corresponding to a mean reduction of 1.03 ± 0.61 min. Control smoothness also improved across repetitions, as reflected by a significant decrease in transition rate from Trial A (0.82 ± 0.09/s) to Trial B (0.69 ± 0.15/s) (paired *t*-test: *t*(7) = −3.22, *p* = 0.015, *d*_*z*_ = 1.14), corresponding to a mean reduction of 0.129 ± 0.114/s.

### B. Indoor Wheelchair Navigation Performance

The interface was next evaluated during indoor wheelchair navigation (Fig. 3). Online decoding was validated using the cursor-control task (Fig. 3(b)). Mean participant-level effective control accuracy was 95.3 ± 2.9% (frame-wise: 93.0 ± 3.1%), with a pooled macro-averaged F1-score of 0.95. Representative EMG activity and decoded control states illustrate stable cruise-control operation during indoor navigation (Fig. 3(c)).

Participants completed four repetitions of the predefined 42 m indoor route using both EMG and joystick control (Fig. 3(d)). Descriptively, completion time under EMG control decreased across trials (Supplementary Note 4), although exploratory pairwise comparisons between EMG trials did not reach statistical significance. Joystick trials were faster and showed smaller variability across repetitions (Supplementary Note 4), with an exploratory improvement observed between Joystick Trial 1 and Trial 3 (paired *t*-test: *t*(7) = 2.54, *p* = 0.039, *d*_*z*_ = 0.90). In parallel, transition rate during EMG navigation decreased from Trial 1 (0.65 ± 0.15/s) to Trial 2 (0.50 ± 0.03/s) in an exploratory paired comparison (paired *t*-test: *t*(7) = 2.63, *p* = 0.034, *d*_*z*_ = 0.93). Transition rates remained low in Trials 3 (0.54 ± 0.13/s) and 4 (0.51 ± 0.05/s), suggesting early stabilization of control behavior.

Completion time was significantly longer under EMG control (3.14 ± 0.40 min) than under joystick control (1.79 ± 0.11 min; paired *t*-test: *t*(7) = 11.67, *p <* 0.0001, *d*_*z*_ = 4.13). The mean paired difference was 1.35 min in favor of joystick control (95% CI: 1.08–1.63 min). This corresponded to approximately 57% of the traversal speed achieved with joystick control.

Route adherence did not differ significantly between control modalities. The percentage of time within the predefined ±0.5 m route-tolerance band was 97.15 ± 2.36% under EMG control and 99.08 ± 1.00% under joystick control (paired *t*-test: *t*(7) = −2.00, *p* = 0.085, *d*_*z*_ = 0.71). Although EMG control was slower, participants generally remained within the predefined tolerance band. This intentionally permissive band assessed route adherence rather than fine trajectory accuracy.

During these supervised indoor trials, no safety events occurred, and all participants completed the trials without collisions, emergency stop interventions, or supervisor overrides. Subjective evaluation indicated generally favourable usability ratings for the EMG cruise-control interface, with a mean SUS score of 79.4 ± 7.4 across healthy participants and individual scores ranging from 70.0 to 90.0. The mean NASA-TLX score was 32.8 ± 11.6, corresponding to low-to-moderate perceived workload.

### C. Outdoor Wheelchair Navigation

Online decoding was validated using the cursor-control task (Fig. 4(a)). Mean participant-level effective control accuracy was 91.4 ± 4.8% (frame-wise: 88.4 ± 5.9%), with a pooled macro-averaged F1-score of 0.91. Following this validation, participants navigated the predefined outdoor route of approximately 320 m (Fig. 4(b)).

**Fig. 4.**
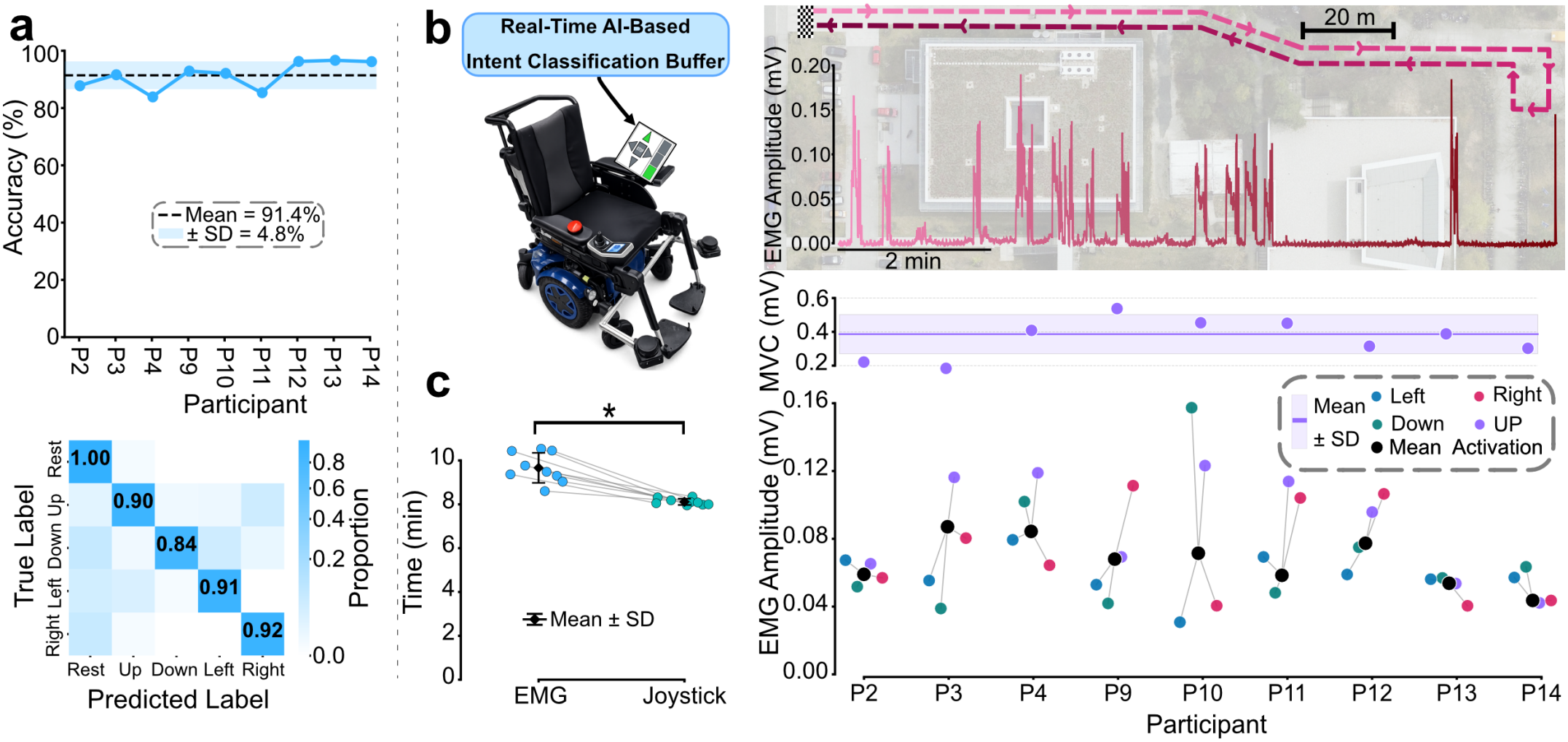
Outdoor wheelchair navigation. (a) Cursor-control performance. Top: participant-level effective control accuracy. Bottom: pooled row-normalized confusion matrix (per-class recall; nonlinear color scale). (b) Experimental setup and representative outdoor recording. Participants navigated a powered wheelchair using the proposed EMG cruise-control interface. The upper-right panel shows the predefined **∼**320 m route overlaid on an aerial map (ArcGIS Map Viewer [37]), with trajectory color indicating time progression. The lower panel shows channel-averaged EMG RMS amplitude for Participant 2, with color likewise indicating time progression. (c) Outdoor navigation performance and EMG amplitude characteristics. Left: route completion time under EMG and joystick control across participants. Top right: participant-level dorsiflexion MVC reference amplitude. Bottom right: EMG amplitudes during navigation; black markers indicate mean RMS during detected EMG activation periods, and colored markers show direction-specific RMS amplitudes within these periods.

Completion times differed significantly between EMG and joystick control (Fig. 4(c)). Participants required 9.66 ± 0.69 min to complete the route using the EMG-based control interface, compared with 8.11 ± 0.14 min using joystick control (paired *t*-test: *t*(8) = 6.84, *p* = 0.0001, *d*_*z*_ = 2.28). The mean difference in completion time was 1.55 min in favor of joystick control. Under identical wheelchair velocity limits, EMG control achieved approximately 84% of joystick-controlled traversal speed.

Lower-limb EMG activity during navigation was characterized using RMS amplitudes within detected activation periods. The dorsiflexion MVC reference amplitude was 0.39 ± 0.12 mV across participants (*n* = 9). During wheelchair navigation, the mean RMS amplitude across participants within detected activation periods was 0.067 ± 0.015 mV (direction-specific values in Supplementary Note 5).

Using the reported activity-detection parameters, amplitude-based EMG activation was detected during 35.5 ± 15.6% of total outdoor driving time. Across the tested baseline percentiles and hysteresis-threshold offsets, the group mean ranged from 28.7% to 48.4%, remaining below 50% for all parameter combinations (Supplementary Fig. 1(a)). Thus, despite the parameter dependence of this estimate, outdoor navigation in the healthy cohort was generally characterized by intermittent rather than continuous EMG activation. During these supervised outdoor trials, no safety incidents occurred, and all participants completed the route without collisions or supervisor intervention.

### D. Outdoor Wheelchair Control in an SCI Participant

A single-case feasibility evaluation was performed in the SCI participant during outdoor wheelchair navigation (Fig. 5). Online decoding was validated using the cursor-control task. The SCI participant was evaluated using four classes (Rest, Up, Left, and Right). The classifier achieved an effective control accuracy of 87.0% (frame-wise: 78.7%), with a macro-averaged F1-score of 0.87 (Fig. 5(a)). Following this validation, the participant successfully completed the outdoor route using EMG control without safety incidents during the supervised trial. The completion time was 10 min 41 s under EMG control compared with 8 min 28 s using conventional joystick control, corresponding to approximately 79% of the navigation speed achieved with joystick control (Fig. 5(c)).

**Fig. 5.**
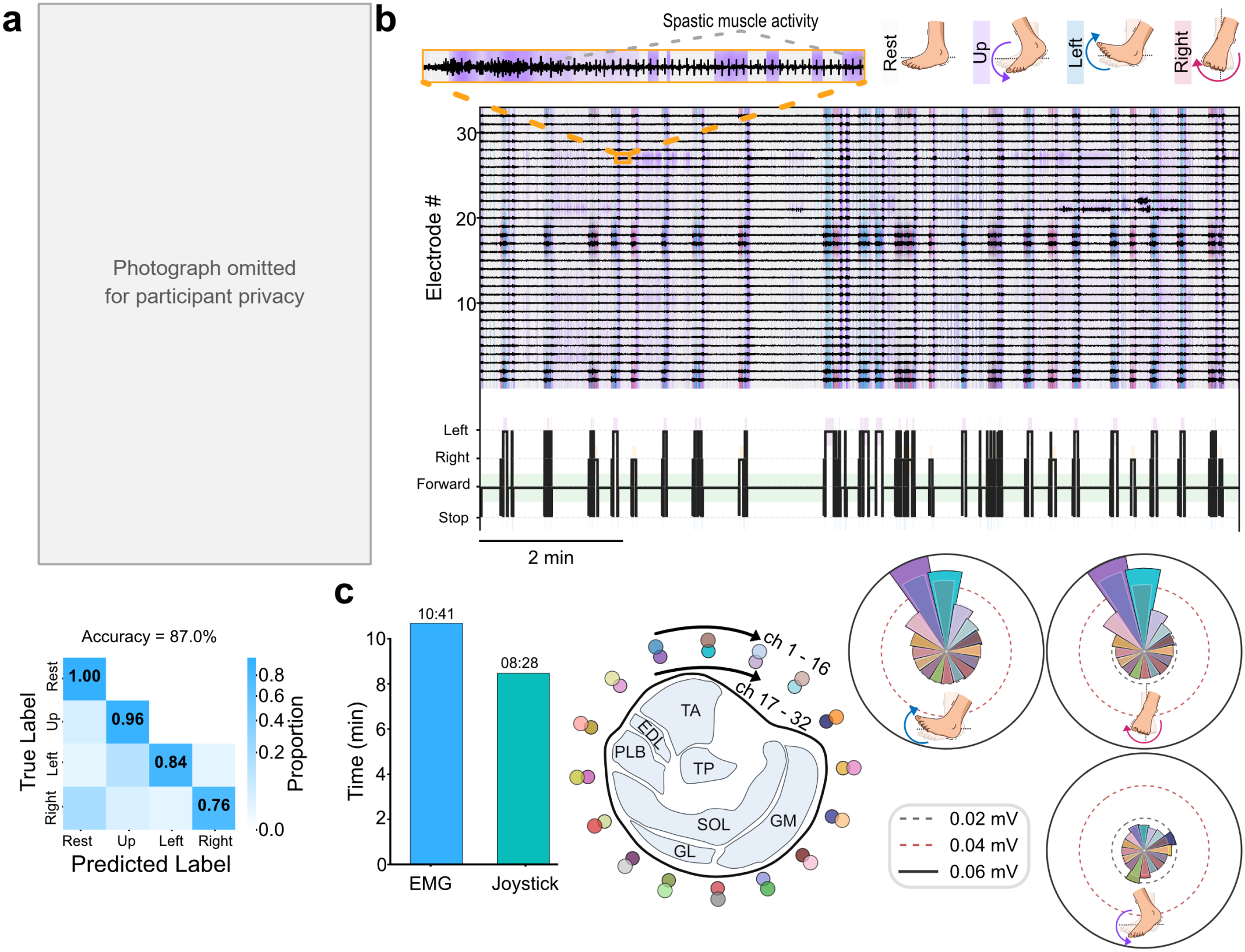
Outdoor wheelchair control in the SCI participant. (a) Photograph of the SCI participant operating the powered wheelchair outdoors using the proposed hands-free EMG cruise-control interface. The photograph is omitted in this preprint for participant privacy. The row-normalized confusion matrix shows decoding performance during the cursor-control validation task for the movement classes in the SCI participant (per-class recall; nonlinear color scale). (b) Outdoor EMG recording. Black traces show filtered, vertically offset EMG signals. Colored segments indicate decoded classes, with intensity proportional to normalized RMS amplitude. The lower panel shows cruise-control states. The inset highlights an example of involuntary spastic muscle activity. (c) Navigation performance and EMG amplitude patterns. Left: completion time for the outdoor route under EMG and joystick control. Center: schematic axial view of the calf showing approximate muscle locations, circumferential electrode placement, and channel groups. Right: polar plots of channel-wise mean EMG RMS amplitude for each decoded class during navigation; sectors represent electrode pairs, with outer and inner bars corresponding to the two electrode rows.

The dorsiflexion MVC reference amplitude for the SCI participant was 0.050 mV, corresponding to approximately 13% of the healthy-participant mean dorsiflexion MVC reference amplitude (0.39 mV), while the mean RMS amplitude within detected EMG activation periods was 0.026 mV (direction-specific values in Supplementary Note 5). Using the reported activity-detection parameters, amplitude-based EMG activation was detected during 37.1% of total driving time (34.8–40.4% across nearby detection settings; Supplementary Fig. 1(b)). Because involuntary spastic muscle activity was observed during the recording, the detected activation periods may include both voluntary command-related activity and involuntary activation and are therefore interpreted descriptively. Subjective evaluation further indicated high usability, with a SUS score of 87.5 and a NASA-TLX score of 38.3, indicating moderate perceived workload.

## IV. Discussion

We developed a hands-free wheelchair interface combining lower-limb EMG decoding with prediction-buffered cruise control and validated it progressively through cursor control, virtual driving, and indoor and outdoor navigation. In healthy participants, decoded commands were successfully transferred to closed-loop wheelchair control, and outdoor navigation reached approximately 84% of joystick-controlled traversal speed. The participant with SCI also successfully completed the outdoor route. Unlike previous wheelchair studies using upper-limb EMG or hand gestures [27]–[29], we demonstrated outdoor navigation using lower-limb EMG.

Lower-limb EMG signals provided decodable information across all three phases, with mean effective control accuracies of 90.9 ± 6.0%, 95.3 ± 2.9%, and 91.4 ± 4.8% in the virtual, indoor, and outdoor phases, respectively (frame-wise: 87.3 ± 7.6%, 93.0 ± 3.1%, and 88.4 ± 5.9%). Because wheelchair control acts on buffer-confirmed commands rather than individual frames, effective control accuracy reflects the decoding reliability that propagates to the control layer, whereas frame-wise accuracy is a conservative per-frame estimate. These accuracies reflect stable target-directed control rather than movement-onset responsiveness. Differences in participant subsets and validation durations also limit direct comparisons across experimental phases.

Direct comparison with previous EMG-based wheelchair systems is limited by differences in task and signal source. Iqbal et al. reported 99.05% offline classification accuracy for five upper-limb gestures in six able-bodied participants and also tested real-wheelchair driving [27]. In contrast, our decoding accuracies were obtained during online cursor control using lower-limb EMG, including a functionally impaired limb in the SCI participant. The interface was further evaluated during indoor and outdoor wheelchair navigation against a joystick benchmark.

The cruise-control strategy enabled navigation without sustained muscle activation by maintaining motion between intermittent user commands. During outdoor navigation, amplitude-based EMG activation was detected during 35.5 ± 15.6% of driving time in healthy participants and 37.1% in the SCI participant, supporting the interpretation that navigation was associated with intermittent rather than continuously elevated lower-limb EMG activity. However, this metric is threshold-dependent and should not be interpreted as a direct measure of voluntary contraction duration or fatigue.

Despite matched velocity limits, joystick control served as a benchmark with greater control flexibility, allowing proportional velocity control and simultaneous forward motion and steering, whereas EMG control used discrete cruise-control states and in-place turning. This, together with the 270–495 ms required to confirm each control-state change, likely contributed to the larger performance gap indoors, where frequent turns and backward sections were required and EMG control reached approximately 57% of joystick traversal speed. In contrast, the longer straight segments and wider turns outdoors were better suited to cruise control, with EMG control reaching approximately 84% of joystick traversal speed.

The proposed interface may complement existing control methods, such as head arrays, chin joysticks, and sip-and-puff systems [8], [11], while preserving the hands, head, and mouth for other activities. Its applicability to individuals with impaired upper-limb function requires further evaluation. The interface could also promote repeated lower-limb engagement during wheelchair use, although potential rehabilitative effects remain speculative and require longitudinal evaluation.

Participants appeared to become familiar with the interface within a single session, as reflected by improved virtual driving performance and decreased indoor transition rates after the first EMG trial. Healthy participants reported favorable usability and low-to-moderate workload, while the SCI participant reported high usability and moderate workload. These findings suggest that the interface was manageable during short-term use, although retention and longer-term performance require further evaluation.

In the SCI participant, effective control accuracy reached 87.0%, compared with a frame-wise accuracy of 78.7%, highlighting the benefit of prediction buffering. Although direct comparison with healthy participants is limited by the reduced number of movement classes, the participant successfully completed the outdoor route despite substantially lower dorsiflexion MVC reference EMG amplitude and involuntary spastic muscle activity (Fig. 5(b)), demonstrating the feasibility of functional wheelchair control under the tested conditions. However, activation-time estimates may include both voluntary and involuntary muscle activity.

Several limitations remain. First, the SCI evaluation demonstrated individual feasibility but included only one participant, who completed cursor-control validation and outdoor navigation. Further evaluation is needed in individuals with more severely impaired lower-limb motor function and limited upper-limb function. Second, the healthy-participant subsets differed across phases, and cursor-control accuracy reflected steady-state decoding after reaction-time exclusion rather than command-transition accuracy. Effective control accuracy describes command reliability rather than responsiveness, as it does not account for the additional latency introduced by the confirmation buffer. Because the cursor task required more frequent command changes than wheelchair driving, effective control accuracy on this task is an approximation of the reliability experienced during navigation. Frame-wise accuracy is additionally reported as a conservative per-frame estimate. Third, the current interface used discrete cruise-control states and in-place turning, which limited maneuverability compared with proportional joystick control. Fourth, the outdoor evaluation included only one trial per control modality per participant, without detailed trajectory-accuracy metrics. Fifth, the permissive ±0.5 m tolerance band used indoors limited sensitivity to fine trajectory differences. Finally, the detected activation-time percentage depended on empirically selected amplitude thresholds and, in the SCI participant, may have included both voluntary and involuntary activity. Long-term robustness and performance under broader real-world navigation conditions remain to be evaluated.

Future work should evaluate larger and more diverse cohorts with different SCI levels, degrees of motor impairment, and other neurological conditions with detectable residual lower-limb EMG activity, such as stroke. Repeated sessions should assess learning, recalibration needs, and robustness to electrode repositioning and day-to-day variability. Future developments should also examine proportional decoding, continuous steering, and shared-control approaches to improve maneuverability and safety, particularly in routes with high turning density or tight navigation requirements [38]–[41].

In conclusion, lower-limb EMG enabled hands-free wheelchair control across virtual and real-world environments. Although slower than joystick control, the interface supported outdoor navigation with intermittent EMG activation in healthy participants and demonstrated individual feasibility in a participant with SCI. These findings support the technical feasibility and further development of lower-limb EMG as a complementary access pathway that could help selected wheelchair users preserve their upper limbs for interacting with doors, objects, and the surrounding environment during mobility.

## Data Availability

Study data cannot be shared due to ethics approval and participant consent restrictions. Aggregated results supporting the main findings are provided in the manuscript and supplementary material. Code is available from the corresponding author upon reasonable request.

## Acknowledgment

The authors thank all participants for their time and effort.

## Conflict of Interest

The authors declare no conflicts of interest.

## Notes

This work was supported by the German Federal Ministry of Research, Technology and Space (BMFTR) through the EMGRoll project (grant 03SV9306) and by the European Research Council (ERC) through the GRASPAGAIN project (grant agreement No. 101118089).

### Competing Interest Statement

The authors have declared no competing interest.

### Clinical Trial

DRKS00042548

### Author Declarations

The Ethics Committee of Friedrich-Alexander University Erlangen-Nuremberg, Germany, granted ethical approval for this study (reference number 25-434-Sm).

