## Supplementary Material for "Lower-Limb Electromyography as a Robust Hands-Free Wheelchair Interface Across Indoor and Outdoor Environments"

Supplementary Table 1. Demographic characteristics and experimental participation of the healthy participants (P1–P14). Age is reported in five-year bands (years). Gender is indicated as M (male) or F (female). The recorded leg denotes the limb used for EMG acquisition and control (R = right, L = left). Participation in each experimental phase is indicated by ✓.

| Participant | Age | Gender | Recorded Leg | Virtual | Indoor | Outdoor |
| --- | --- | --- | --- | --- | --- | --- |
| P1 | 25–29 | F | R | ✓ | ✓ | – |
| P2 | 25–29 | M | L | ✓ | ✓ | ✓ |
| P3 | 25–29 | F | R | ✓ | ✓ | ✓ |
| P4 | 25–29 | F | L | ✓ | ✓ | ✓ |
| P5 | 25–29 | M | L | ✓ | ✓ | – |
| P6 | 25–29 | F | R | ✓ | ✓ | – |
| P7 | 25–29 | F | R | ✓ | ✓ | – |
| P8 | 25–29 | M | R | ✓ | ✓ | – |
| P9 | 25–29 | M | R | – | – | ✓ |
| P10 | 25–29 | F | R | – | – | ✓ |
| P11 | 20–24 | M | R | – | – | ✓ |
| P12 | 25–29 | M | L | – | – | ✓ |
| P13 | 25–29 | M | R | – | – | ✓ |
| P14 | 25–29 | M | R | – | – | ✓ |

Supplementary Table 2. Clinical and experimental characteristics of the SCI participant. The recorded leg denotes the limb used for EMG acquisition and control.

| Participant | Age | Gender | Sensory Level | AIS | Recorded Leg | Phase |
| --- | --- | --- | --- | --- | --- | --- |
| P15 | 40–44 | M | T12 | A | L | Outdoor |

#### *Supplementary Note 1. Software and computing hardware*

The system interfaced with the Muovi probe to stream EMG signals and store raw recordings together with synchronized movement labels for offline training and evaluation. A single graphical user interface supported both cursor-control and virtual driving paradigms. All EMG signals, decoded predictions, and control-interface states, including cursor position and cruise-control commands, were continuously recorded for offline analysis and performance evaluation. During wheelchair experiments, EMG processing and sensor data recording were performed on an onboard computer equipped with an Intel Core i9-13900E CPU, an NVIDIA RTX 2000 Ada GPU, and 64 GB RAM.

#### *Supplementary Note 2. Calibration sequence*

The cursor had a constant speed of 0.5 units/s, corresponding to approximately 2 s per movement phase, followed by a 1 s pause. Rest trials consisted of a 5 s static presentation at the origin followed by a 1 s pause. The training sequence comprised rest, dorsiflexion, plantarflexion, leftward movement, rightward movement, and rest. The sequence was repeated in reverse order to reduce ordering effects.

#### *Supplementary Note 3. Sensitivity analysis of the EMG activation detection*

To evaluate the robustness of the estimated activation-time percentage, we performed a post hoc sensitivity analysis by varying the baseline percentile from 10 to 40 and the activation-onset/offset threshold offsets from 0.0075/0.00375 mV to 0.0125/0.00625 mV around the reported settings (Supplementary Fig. 1). This analysis was performed at the group level for the healthy-participant outdoor dataset and descriptively for the SCI participant.

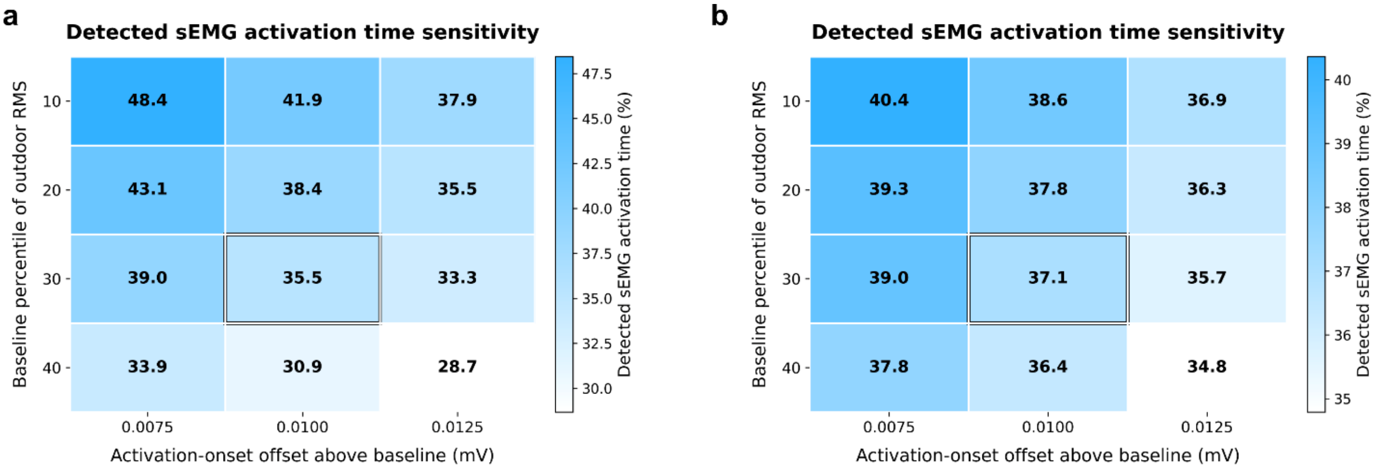



Supplementary Fig. 1. Sensitivity analysis of detected EMG activation time during outdoor wheelchair navigation. (a) The healthy-participant group mean and (b) the SCI participant estimate are shown across baseline-percentile and hysteresis-threshold settings. The black rectangle indicates the parameter setting used for the reported analysis: 30th-percentile baseline, activation-onset threshold of baseline + 0.0100 mV, and activation-offset threshold of baseline + 0.0050 mV. For healthy participants, the reported estimate was $35.5 \pm 15.6$%, with group means ranging from 28.7% to 48.4% across tested settings. For the SCI participant, the reported estimate was 37.1%, with values ranging from 34.8% to 40.4%.

### *Supplementary Note 4. Indoor completion time per trial*

EMG control (T1: $3.64 \pm 0.99$ min; T2: $3.11 \pm 0.34$ min; T3: $2.96 \pm 0.43$ min; T4: $2.87 \pm 0.32$ min)

Joystick control (T1: $1.92 \pm 0.27$ min; T2: $1.75 \pm 0.08$ min; T3: $1.73 \pm 0.09$ min; T4: $1.76 \pm 0.10$ min)

### *Supplementary Note 5. Direction-specific RMS amplitudes during outdoor navigation*

Healthy participants. Direction-specific analysis within detected activation periods yielded mean RMS amplitudes of $0.089 \pm 0.031$ mV for Up, $0.071 \pm 0.038$ mV for Down, $0.059 \pm 0.014$ mV for Left, and $0.072 \pm 0.029$ mV for Right.

SCI participant. Direction-specific analysis within detected activation periods yielded mean RMS amplitudes of 0.028 mV for Up, 0.028 mV for Left, and 0.024 mV for Right.
